# Accumulated Nurse Experience and Productivity in a Public Digital Clinic

**DOI:** 10.64898/2026.12.22.26371208

**Authors:** Vivi Mauno, Alex Kivimäki, Alexandra Dahlberg, Riikka-Leena Leskelä, Aaro Mustonen, Mika Kortelainen

## Abstract

Access to public primary care digital clinics has expanded rapidly in Finland, yet quantitative evidence on how healthcare professionals adapt to working in a digital clinic remains limited. Using register and log-level data from 118,951 digital clinic chats handled by 277 nurses in the Päijät-Häme Wellbeing Services County (April 2023– August 2025), we examined how chat length changed as nurses accumulated digital clinic experience. Nurse fixed effects models revealed a statistically significant negative within-nurse association between cumulative experience and chat length (β = −5.95 min per 1,000 chats (95% CI −7.11 to −4.80)). The association was consistent across all symptom groups. Experienced nurses also managed substantially more simultaneous chats. These findings provide quantitative evidence of a learning curve in digital nursing and can inform workforce planning and training for digital health services.

## Introduction

Access to Finnish public healthcare through digital clinics has increased dramatically since the start of the COVID-19 pandemic. By May 2025, over 4.3 million individuals living in Finland had gained access to a public primary care digital clinic (https://sotedatalab.fi/uutinen/julkisten-digiklinikoiden-vaestokattavuus-nousi-toukokuussa-2025-jo-yli-43-miljoonaan/). A significant driver of this increase is the expectation that digital health services, such as digital clinics, have the potential to improve access to care, quality of care, and the productivity of healthcare delivery while cutting costs ^1–4^. Based on this, significant public sector investments have been made in the digitalization of primary healthcare.

Together with the rapid expansion in access to digital clinics, the number of healthcare professionals working in these services has also increased ^5,6^. A key factor determining how quickly the envisioned productivity and cost-cutting gains can be realized is how fluently the professionals learn to use the digital tools and optimize their workstreams ^7,8^. Since digitalization may change the nature of clinical work drastically, it is to be expected that reaching the anticipated productivity gains may take some time. In digital clinics, nurses must adapt to fundamentally different modes of patient assessment and interaction. The limited availability of visual and auditory cues restricts traditional clinical assessment, although patients can share photographs and video calls could be used in some cases. Furthermore, whereas telephone or in-person consultations typically involve a single patient encounter at a time, digital clinic nurses often manage multiple simultaneous chat sessions, which increases task fragmentation and heightens vulnerability to interruptions. Additionally, the care in the digital clinic can be mediated by a guardian or a caregiver, introducing an additional layer of potential miscommunication ^9^. Nurses transitioning to digital clinic environments must therefore acquire fundamentally new competencies and adapt to novel workflow paradigms.

Prior research on healthcare personnel in digital clinics has been predominantly qualitative, focusing on their experiences with digital services, as well as on leadership and learning related to different digital tools in primary care ^6,10^. However, quantitative evidence on how healthcare personnel adapt to new digital clinic settings and how their performance develops over time remains limited ^11^. Important knowledge gaps remain regarding, for example, how the productivity and time used per patient of healthcare professionals change as they gain experience: is there a clear learning curve that can be observed?

Some evidence on learning by doing in healthcare does exist, though it is concentrated in specialty care. KC and Staats examine the effect of focal and related experience on surgeon performance, Huckman and Pisano measure how experience across different hospitals affects surgeon outcomes, and Lundborg et al. observe that physicians’ learning effects translate into patient health outcomes after approximately 150 heart attack treatments ^12–14^. These studies suggest that cumulative experience improves professional performance, though the magnitude and pace of learning vary across settings. However, these studies focus on narrow clinical contexts, and their generalizability to primary care settings remains limited.

This study contributes to the existing literature by providing quantitative insights into the learning curve, use of time and productivity of nurses working in a digital clinic, offering timely support to healthcare decision-makers regarding the organization, training and productivity of digital primary care work. Using register data and log-level data from the public digital clinic of Päijät-Häme Wellbeing Service County, we examine how the length of digital clinic chats changes as nurses accumulate experience in digital clinic work. We measure experience by the number of digital clinic chats a nurse has completed at any given point in time.

Finland has a tax-funded healthcare system, in which public healthcare services are organized by regions called Wellbeing Service Counties (WSCs) (https://stm.fi/en/health-services). Päijät-Häme, one of Finland’s 21 WSCs, has approximately 206,000 inhabitants. The region has relatively long experience with digital primary care services, having been the first region to introduce a digital clinic as early as in 2021 (https://harjunterveys.fi/ajankohtaista/harjun-terveyden-ensimmainen-vuosi-sujui-odotusten-mukaisesti-hoidon-saatavuus-on-parantunut-kaikissa-toiminta-alueen-kunnissa). During the study period, health services in Päijät-Häme were provided by both public and private service providers, and digital services were mainly produced by private providers or public-private healthcare joint ventures. Initially, the service covered only part of the region, but the digital clinic was expanded to cover the entire WSC in January 2023. The digital clinic platform was further updated in April 2023, which also marks the beginning of our study period.

## Results

### Characteristics of digital clinic nurses

The study population comprised 277 individual nurses and their digital clinic chats, as the clinic is nurse-led and physicians contribute on a consultation basis only. Experience categories were calculated based on the cumulative number of all digital clinic chats handled by each nurse, including chat types later excluded from the outcome analysis, such as chats that started and ended on different days. This ensures that the experience measure reflects the nurse’s true workload history. As a result, 21.30% of nurses do not appear in the lowest experience category (<10) in the analytical sample, as their earliest discussions in the filtered dataset already exceeded this threshold.

As cumulative experience increases, the number of nurses contributing observations naturally decreases. Fewer nurses reach higher experience categories due to turnover, part-time work, or having joined the digital clinic later during the study period. Consequently, the highest experience category (≥1,500 chats) comprises only 27 nurses, representing those nurses with the longest digital clinic careers in the data. These nurses account for 74,168 chats, reflecting a substantial share of the total analytical sample. The declining number of nurses across experience categories should be considered when interpreting the learning curve results, as estimates at higher experience levels are based on a progressively more selected group of nurses.

Cumulative experience groups for the nurses identified in the digital clinic can be found in Table 1.

**Table 1:** Digital clinic nurses by cumulative experience group.

| **Cumulative experience group** | **n nurses (percentage)** | **Share of chats, n (percentage)** |
|---|---|---|
| **All** | **277 (100.0)** | **118,951 (100.0)** |
| <10 | 218 (78.70) | 936 (0.79) |
| 10–49 | 246 (88.81) | 3,018 (2.54) |
| 50–99 | 144 (51.99) | 2,745 (2.31) |
| 100–499 | 103 (37.18) | 14,392 (12.10) |
| 500–999 | 49 (17.69) | 13,033 (10.96) |
| 1,000–1,499 | 32 (11.55) | 10,659 (8.96) |
| ≥1,500 | 27 (9.75) | 74,168 (62.35) |

*Notes: Due to the experience groups being cumulative, one nurse may be observed in more than one group, bringing the total N of nurses in all groups over 277.*

### Digital clinic chats

A total of 118,951 chats were found, of which 3,495 (2.9%) included a video call (Table 2). The most common reasons for the digital clinic chats were respiratory and dermatological symptoms and mental health issues. The symptom groups for chats were defined by the ICPC-2 and ICD-10 codes found in the EHR system recordings corresponding to the digital clinic chats. Due to the digital clinic being a nurse-led service, the majority of codes were symptom-describing ICPC-2 codes. The exact definitions for each group can be found in Supplementary Information, ST1. We note that many chats were coded as broad categories or lacked an informative coded diagnosis (ICD-10 or ICPC-2). This reflects a well-known feature of first contacts in primary care: a substantial share of encounters are general advice rather than consultations for specific diseases.

**Table 2:** Chat statistics.

| **Variable n (percentage)** |  |  |
|---|---|---|
| Digital clinic primary care chats | 118,951 (100.0) |  |
| Chats including a video call | 3,495 (2.9) |  |
| Digital clinic primary care patients | 35,732 (100.0) |  |
| *Chats by symptoms serving as a reason for a digital clinic chat* |  |  |
| Symptom | n of chats (percentage) | Length in minutes, median and mean (SD) |
| **All digital clinic chats** | **118,951 (100.00)** | **25.90, 40.47 (45.37)** |
| Non-informative ICPC-2 or ICD-10 code | 60,368 (50.75) | 25.80, 41.0 (47.10) |
| **Respiratory** | 18,968 (15.95) | **21.00, 34.89 (40.18)** |
| **Dermatological** | 13,060 (10.98) | **31.20, 46.49 (47.47)** |
| **ental health** | 8,614 (7.24) | **31.40, 41.34 (39.90)** |
| **Urinary tract in ection (UTI)** | 5,683 (4.78) | **20.30, 34.76 (43.83)** |
| **Ophthalmological** | 5,469 (4.60) | **27.70, 43.64 (45.99)** |
| *Other<sup>1</sup>* | 67,157 (56.46) | *25.90, 40.99 (46.83)* |
| Musculoskeletal | 3,134 (2.63) | 28.95, 43.00 (44.32) |
| Heartburn and upper stomach | 1,584 (1.33) | 33.10, 47.93 (48.41) |
| Gastroenteritis | 1,389 (1.17) | 18.00, 31.65 (37.88) |
| Sexually transmitted infections (STIs) | 682 (0.57) | 18.70, 33.68 (42.92) |
| *Chats by nurses’ cumulative experience group<sup>2</sup>* |  |  |
| Cumulative experience group | n of chats (percentage) | Length in minutes, median and mean (SD) |
| <10 | 936 (0.79) | 30.5, 47.49 (61.10) |
| 10–49 | 3,018 (2.54) | 30.5, 48.99 (59.60) |
| 50–99 | 2,745 (2.31) | 31.5, 48.25 (57.10) |
| 100–499 | 14,392 (12.10) | 31.35, 48.18 (53.24) |
| 500–999 | 13,033 (10.96) | 28.5, 41.47 (42.81) |
| 1,000–1,499 | 10,659 (8.96) | 29.0, 42.48 (44.09) |
| ≥1,500 | 74,168 (62.35) | 23.7, 37.78 (42.57) |
| All | 118,951 (100.00) | 25.9, 40.47 (45.37) |

*Notes:*
*1) Joint group for: Non-informative ICPC-2 or ICD-10 code, Musculoskeletal, Heartburn and upper stomach, Gastroenteritis and Sexually transmitted infections (STIs)*
*2) Experience measured as the number of previous digital clinic chats the nurse has had*

Chats were grouped by the nurse’s cumulative number of prior digital clinic chats at the time of the chat (Table 2). The majority of chats (62.4%) were in the most experienced group, highlighting a structural feature of cumulative exposure measures. This is because the ≥1,500 group is open-ended, experienced nurses completed more chats per working day, and experience had more time to accumulate towards the end of the study period.

This concentration of observations should be kept in mind when interpreting estimates at higher experience levels.

### Characteristics of digital clinic patients

A total of 35,732 primary care patients were identified in the digital clinic during the study period. The majority of patients were female (65.5%), and the mean age was 41.4 years (median 39). Most patients resided in urban municipalities (76.8%), followed by semi-urban (17.0%) and rural municipalities (5.8%).

Learning curves of the nurses showed that previous experience was associated with shorter chat lengths

The association between nurses’ previous digital clinic experience and chat length was tested statistically. Our outcome was the length (in minutes) of each digital clinic chat (henceforth “chat length”). The main predictor was the nurse’s experience (exp), defined as the number of digital clinic chats completed previously.

### Association between nurses’ experience and chat length

Since the same nurse was observed in the data multiple times, we tested the association with three fixed effects (FE) models, controlling for all time-invariant differences across the nurses in the sample: a linear, a logarithmic and a quadratic FE model ^15^. Standard errors were clustered at the nurse level, since within-nurse correlation would otherwise leave conventional standard errors too small. In addition, we present Ordinary Least Squares (OLS) results as a baseline for comparison in the Supplementary Information SF3 and SF4.

Fixed effects estimation identified a small number of singleton observations across all symptom groups, which were automatically excluded from the analysis (see Supplementary Information ST5 for details). The final analytical sample comprised 118,928 chats handled by 254 nurses. By symptom group, the number of chats included in the analysis was as follows: Respiratory (n = 18,949), Dermatological (n = 13,017), Mental Health (n = 8,589), Other (n = 67,127), Urinary Tract Infections (n = 5,662), and Ophthalmological conditions (n = 5,441). The proportion of excluded singletons regarding chats was negligible across all groups, ranging from 0.02% (All: 23 of 118,951) to 0.51% (Ophthalmological: 28 of 5,469) of total observations, indicating that the exclusions had minimal impact on the representativeness of the results. However, the share of excluded nurses was large in some groups, up to 31, 36 and 37 % for the Urinary Tract Infection, Ophthalmological and Dermatological groups, respectively.

The FE quadratic model provided the best fit (AIC = 1,231,169, see Supplementary Information ST3 for exact model fits). While the individual polynomial terms did not reach statistical significance (β₁ = −3.00, p = 0.249; β₂ = −0.38, p = 0.142) due to collinearity between the linear and quadratic terms, a joint Wald test confirmed their combined contribution was highly significant (F = 131.3, p < 0.001, clustered at the nurse level, see Supplementary Information ST6). This is consistent with the known multicollinearity between polynomial terms and does not indicate a lack of association.

Figure 1 presents the predicted chat lengths from the FE models for the pooled sample (N = 118,928 chats; 254 nurses).

**Figure 1:**
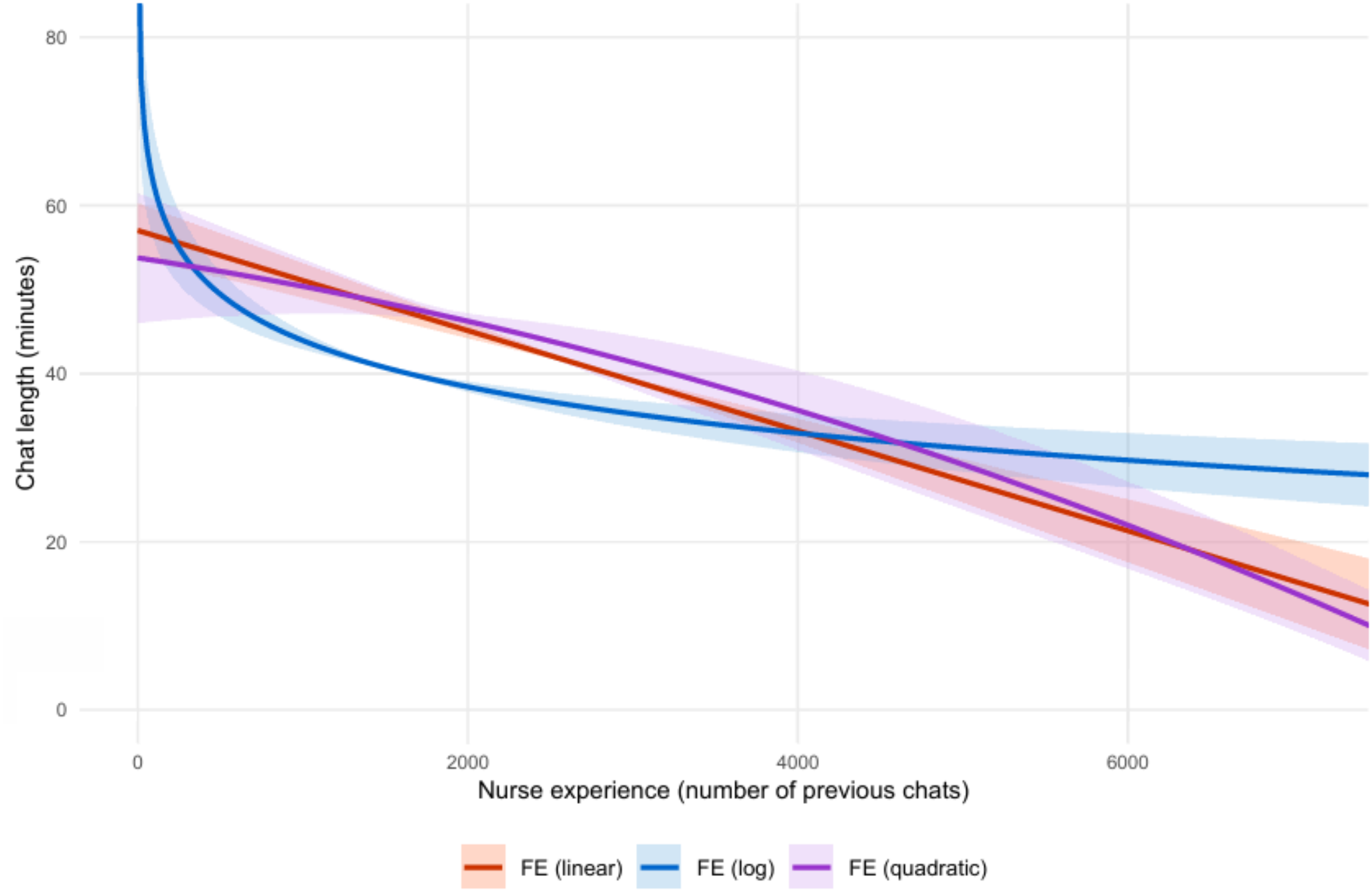
Association of cumulative nurse experience with chat length, FE models, all chats. Predicted chat length (minutes) from the nurse fixed effects models. Shaded areas represent 95% confidence intervals based on cluster-robust standard errors at the nurse level. Total sample: n = 118,928 chats handled by 254 nurses.

The nurse FE linear model revealed a statistically significant negative within-nurse association between cumulative experience and chat length (β = −5.95 minutes per 1,000 additional chats, SE = 0.59, 95% CI [−7.11, −4.80], p <0.001, two-tailed). Under the FE logarithmic specification, which assumes diminishing returns, the learning gains were mostly in the early stages of nurse experience (β = −7.95, SE = 1.21, 95% CI [−10.33, −5.57], p <0.001, two-tailed).

All FE specifications consistently indicate that chat length decreases with cumulative nurse experience. The FE linear model indicates a constant reduction of approximately 6 minutes per 1,000 chats. The FE logarithmic model suggests the largest gains occur during the initial stages of a nurse’s career, with diminishing returns thereafter. The FE quadratic model, while providing the best statistical fit, indicates an approximately 3-minute reduction per 1,000 chats at the start of a nurse’s career, with the rate of decline accelerating as experience accumulates.

The estimates per 1,000 additional chat’s experience for the pooled sample can be found in Table 3.

**Table 3:** Nurse fixed effect estimates, experience per 1,000 chats, all chats (N= 118,928; 254 nurses)

| Model | Term | β | SE (clustered) | 95% CI | p-value |
|---|---|---|---|---|---|
| FE (linear) | exp (per 1,000 chats) | −5.95 | 0.59 | [−7.11, −4.80] | <0.001 |
| FE (log) | log(exp + 1) | −7.95 | 1.21 | [−10.33, −5.57] | <0.001 |
| FE (quadratic) | exp (per 1,000 chats) | −3.00 | 2.60 | [−8.11, 2.11] | 0.249 |
|  | exp<sup>2</sup> (per (1,000 chats)<sup>2</sup>) | −0.38 | 0.26 | [−0.90, 0.13] | 0.142 |

*Dependent variable: chat duration in minutes. Experience is expressed in thousands of prior chats. β represents the estimated change in chat duration per 1,000 additional prior chats (linear model), per unit increase in log(exp + 1) (log model), or per unit change in the respective polynomial term (quadratic model; the squared term is per (1,000 chats)<sup>2</sup>). Standard errors are clustered at the nurse level. 95% CIs are based on the t-distribution with G − 1 degrees of freedom, where G is the number of nurses. Nurses with only one chat (singletons) are excluded from the fixed effects estimation. All tests two-tailed, α = 0.05.*

### Association by symptom group

The association was tested separately for the five most common symptom groups: Respiratory, Dermatological, Mental Health, UTI and ophthalmological. The four less frequent groups were excluded from the group-level analyses due to insufficient sample sizes and limited temporal distribution of observations. The group “Other” comprises all chats that do not belong to the five individually analyzed symptom groups.

The within-nurse negative association between experience and chat length was observed in all six groups (the five symptom groups and Other) (Table 4; Figure 2). Figure 2 presents the predicted chat lengths from the FE quadratic model, stratified by symptom group. Across all groups, a clear downward trajectory is observed, with chat length declining as nurse experience accumulates. The decline appears most pronounced in the Respiratory (b) and Mental Health groups (d). Urinary Tract Infection (e) chats exhibit a somewhat more gradual decline, while Dermatological (c) and Ophthalmological (f) chats display a comparatively flatter learning curve. Notably, the confidence intervals widen at higher experience levels across all groups, reflecting the decreasing number of nurses contributing observations at the upper end of the experience distribution. The negative chat durations predicted beyond approximately 6,000 chats in the Mental Health (panel d) of Figure 2 result from extrapolating the fitted lines beyond the range where most observations lie; the linear estimate should be interpreted as the average within-nurse change in chat length per 1,000 previous chats over the observed experience range, not as evidence that chat length continues to decrease indefinitely.

**Figure 2:**
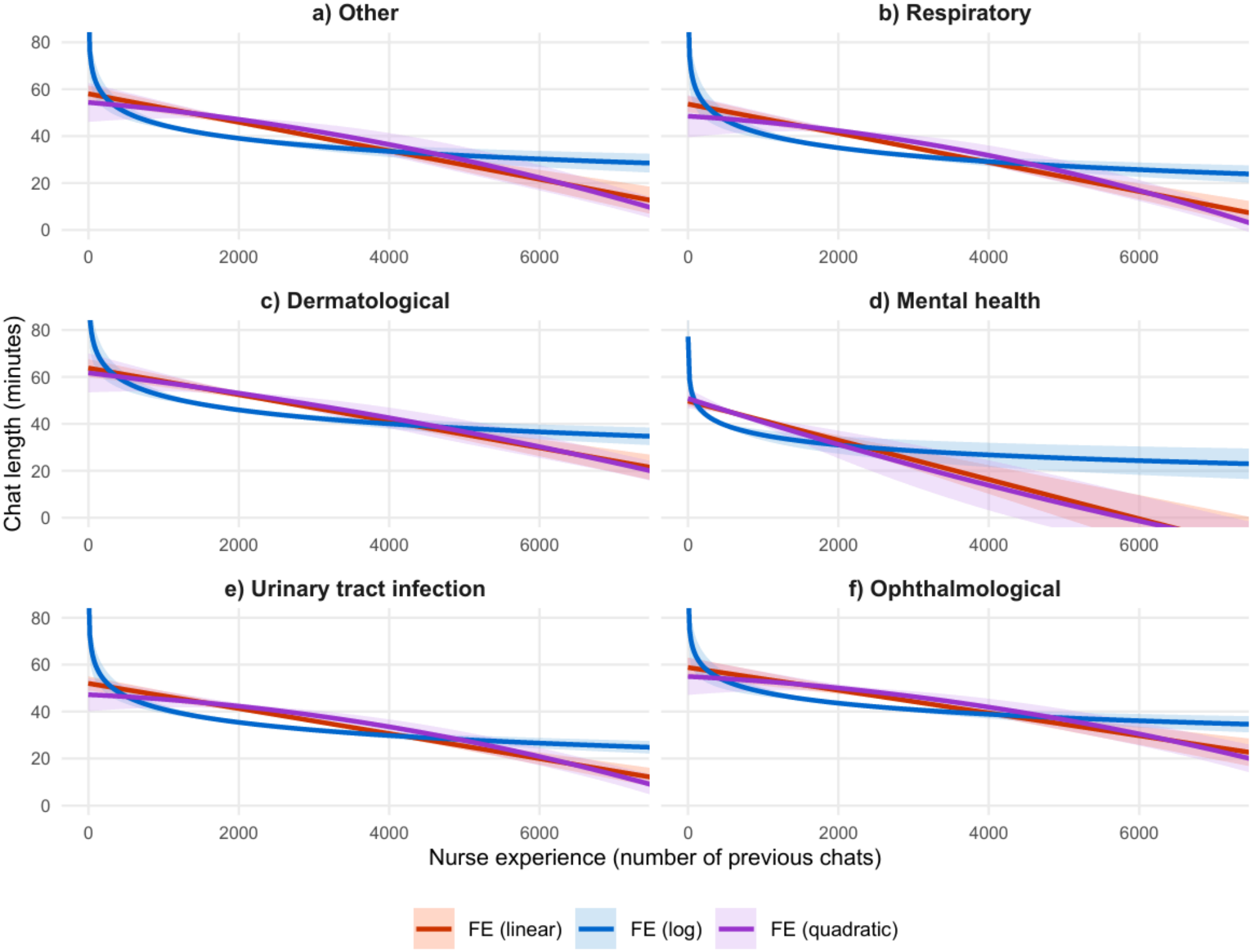
Association of cumulative nurse experience with chat length, FE models, stratified by symptom group. Predicted chat length (minutes) from the nurse fixed effects models, stratified by symptom group. Shaded areas represent 95% confidence intervals based on cluster-robust standard errors at the nurse level. See ST5 for sample Ns per group.

**Table 4:** Nurse fixed effects estimates by symptom group, experience per 1,000 chats.

| **Symptom group** | **Model** | **Term** | **Multiplier** | **Estimate** | **Std. error** | **95% CI low** | **95% CI high** | **Statistic** |
|---|---|---|---|---|---|---|---|---|
| All | FE (linear) | exp | × 1,000 | -5.95 | 0.59 | -7.11 | -4.80 | -10.16 |
|  | FE (log) | log(exp + 1) | × 1 | -7.95 | 1.21 | -10.33 | -5.57 | -6.59 |
|  | FE (quadratic) | exp | × 1,000 | -3.00 | 2.60 | -8.11 | 2.11 | -1.16 |
|  | FE (quadratic) | exp<sup>2</sup> | × 1,000,000 | -0.38 | 0.26 | -0.90 | 0.13 | -1.47 |
| Dermatological | FE (linear) | exp | × 1,000 | -5.66 | 0.61 | -6.88 | -4.44 | -9.24 |
|  | FE (log) | log(exp + 1) | × 1 | -8.52 | 1.37 | -11.24 | -5.80 | -6.24 |
|  | FE (quadratic) | exp | × 1,000 | -3.88 | 2.64 | -9.13 | 1.37 | -1.47 |
|  | FE (quadratic) | exp<sup>2</sup> | × 1,000,000 | -0.23 | 0.27 | -0.76 | 0.30 | -0.85 |
| Mental health | FE (linear) | exp | × 1,000 | -8.36 | 1.03 | -10.40 | -6.33 | -8.15 |
|  | FE (log) | log(exp + 1) | × 1 | -6.07 | 1.09 | -8.23 | -3.91 | -5.56 |
|  | FE (quadratic) | exp | × 1,000 | -10.31 | 3.18 | -16.62 | -4.01 | -3.24 |
|  | FE (quadratic) | exp<sup>2</sup> | × 1,000,000 | 0.27 | 0.34 | -0.41 | 0.95 | 0.79 |
| Ophthalmological | FE (linear) | exp | × 1,000 | -4.84 | 0.68 | -6.21 | -3.46 | -7.07 |
|  | FE (log) | log(exp + 1) | × 1 | -6.82 | 1.31 | -9.46 | -4.19 | -5.21 |
|  | FE (quadratic) | exp | × 1,000 | -1.64 | 2.26 | -6.19 | 2.91 | -0.72 |
|  | FE (quadratic) | exp<sup>2</sup> | × 1,000,000 | -0.41 | 0.22 | -0.86 | 0.04 | -1.81 |
| Other | FE (linear) | exp | × 1,000 | -6.07 | 0.62 | -7.30 | -4.84 | -9.71 |
|  | FE (log) | log(exp + 1) | × 1 | -8.01 | 1.30 | -10.56 | -5.46 | -6.19 |
|  | FE (quadratic) | exp | × 1,000 | -2.74 | 2.72 | -8.11 | 2.62 | -1.01 |
|  | FE (quadratic) | exp<sup>2</sup> | × 1,000,000 | -0.43 | 0.27 | -0.97 | 0.10 | -1.60 |
| Respiratory | FE (linear) | exp | × 1,000 | -6.20 | 0.57 | -7.34 | -5.06 | -10.88 |
|  | FE (log) | log(exp + 1) | × 1 | -8.48 | 1.42 | -11.32 | -5.63 | -5.96 |
|  | FE (quadratic) | exp | × 1,000 | -1.99 | 2.81 | -7.61 | 3.64 | -0.71 |
|  | FE (quadratic) | exp<sup>2</sup> | × 1,000,000 | -0.55 | 0.29 | -1.13 | 0.03 | -1.89 |
| Urinary tract infection | FE (linear) | exp | × 1,000 | -5.34 | 0.46 | -6.27 | -4.41 | -11.54 |
|  | FE (log) | log(exp + 1) | × 1 | -8.04 | 1.09 | -10.23 | -5.86 | -7.41 |
|  | FE (quadratic) | exp | × 1,000 | -1.48 | 2.11 | -5.73 | 2.76 | -0.70 |
|  | FE (quadratic) | exp<sup>2</sup> | × 1,000,000 | -0.49 | 0.22 | -0.93 | -0.04 | -2.22 |

*Dependent variable: chat duration in minutes. Nurse fixed effects models with standard errors clustered at the nurse level. Experience is expressed in thousands of prior chats. Coefficients of linear experience terms are per 1,000 chats, and coefficients of squared terms are per (1,000 chats)<sup>2</sup>. Log-transformed terms are unchanged. 95% CIs are based on the t-distribution with G − 1 degrees of freedom, where G is the number of nurses in each model. Nurses with only one chat (singletons) are excluded from the fixed effects estimation. p-values below 0.001 are reported as <0.001. All tests two-tailed, α = 0.05. Singleton observations excluded (see Supplementary Information ST5).*

Table 4 presents the corresponding coefficient estimates per 1,000 chats (for estimates per one chat, see Supplementary Information ST4). The FE quadratic model provided the best statistical fit across all symptom groups by AIC; for Mental health, BIC slightly favoured the linear model (Supplementary Information ST3, AIC/BIC comparison). While the individual polynomial terms did not always reach statistical significance due to the inherent collinearity between the linear and quadratic terms, joint Wald tests confirmed their combined significance across all groups (all p < 0.001; F-statistics ranging from 34.4 to 131.9; Supplementary Information ST6). The FE linear model revealed a statistically significant negative within-nurse association between cumulative experience and chat length across all groups (all p < 0.001), with estimated reductions ranging from approximately 5 to 8 minutes per 1,000 chats handled. The FE logarithmic specification indicated that learning gains were concentrated in the early stages of professional experience, with coefficients ranging from −6.07 (Mental health) to −8.52 (Dermatological), all statistically significant (p < 0.001). The direction and magnitude of the learning effect were broadly consistent across symptom groups, suggesting that the observed productivity gains are not driven by a specific clinical area but reflect a general learning process within the digital clinic setting. All regression results, including the OLS results, can be found in the Supplementary Information, ST4.

### Experienced nurses had more daily and simultaneous chats

The number of potentially overlapping chats that nurses have in the digital clinic was calculated as a total number of chats done per day (daily chats) and number of active chats per hour. In the lower experience groups, the average number of chats per working day (SD) was 1.38 (0.93), 2.38 (2.88) and 3.58 (4.64) for the <10, 10– 49 and 50–99 prior chats groups, respectively. The higher experience groups handled considerably more chats per day: 5.93 (5.98), 10.02 (7.31), 12.92 (7.19) and 14.19 (6.62) for the 100–499, 500–999, 1,000–1,499 and ≥1,500 groups, respectively.

Table 5 presents the average number of simultaneously active chats by nurse experience group. Nurses with fewer than 10 prior chats managed an average of 1.29 simultaneous chats (SD = 0.70, median = 1), whereas the most experienced nurses (≥1,500 chats) handled an average of 3.15 simultaneous chats (SD = 2.12, median = 3). The progression is approximately monotonic across experience categories, with a particularly pronounced increase beyond the 100-chat threshold.

**Table 5:** Number of active digital clinic chats per nurse, per hour, per experience group.

| Experience group | Mean | Median | Minimum | Maximum | SD |
|---|---|---|---|---|---|
| <10 | 1.29 | 1 | 1 | 6 | 0.70 |
| 10-49 | 1.60 | 1 | 1 | 10 | 1.17 |
| 50-99 | 1.93 | 1 | 1 | 10 | 1.43 |
| 100-499 | 2.25 | 2 | 1 | 18 | 1.67 |
| 500-999 | 2.75 | 2 | 1 | 15 | 1.90 |
| 1,000-1,499 | 3.10 | 3 | 1 | 17 | 2.05 |
| ≥1,500 | 3.15 | 3 | 1 | 25 | 2.12 |

Additional information on the simultaneous chats per day and the constructed activity logs and work days can be found in Supplementary Information ST7.

### Patients tended to answer faster than nurses

Chat length depends on patients as well as nurses. Therefore, we analyzed the average response times of the patients and the nurses, calculated as an average throughout the whole study period. The average response times of patients were overall shorter than the response delays of the nurses, with 79.5 % of the patients and 53.1 % of the nurses answering in under 5 minutes. Most nurses and patients did however respond in under ten minutes (91.6% of patients and 69.3% of nurses; see Supplementary Information ST8).

Due to data limitations, the response times could not be calculated per individual digital clinic chat.

## Discussion

Much of the existing research on nurses in digital care has been qualitative, focusing on their experiences or broad e-health competencies ^6,10,16,17^. Quantitative evidence on how nurses’ performances change over time, particularly measures of productivity in public digital clinics, remains scarce. Our analysis adds to the literature by providing quantitative data on digital clinic nurse productivity and learning-by-doing. Using detailed digital clinic chat logs, we examined how chat length varies with a nurse’s accumulated experience.

We note that many chats were coded (ICPC-2 or ICD-10) with non-specific or administrative codes such as health counselling and follow-up, or lacked a coded symptom or diagnosis (ST 2). Diagnosis coding in Finnish primary care is known to be incomplete and inconsistent ^18^, and in a nurse-led digital clinic a substantial share of contacts likely concern advice rather than a specific condition. Consequently, the sample sizes within each symptom subgroup were different. This limitation means caution is warranted in interpreting subgroup differences, but the overall pattern is clear.

In the pooled analysis, the coefficient on experience (number of previous digital clinic chats) was negative and statistically significant. This suggests that the observed effect reflects a general learning process in digital clinic work rather than being driven by a specific type of case. In practical terms, nurses with more experience in digital clinic work have slightly shorter chats. More importantly, the negative association across groups is consistent with a robust within-nurse learning effect. Under the log specification, which assumes diminishing returns, the learning effect appears to be strongest in the early stages of digital clinic experience, suggesting a steep initial learning curve. However, the best-fitting quadratic model implied that the decline accelerates as experience is gained.

In addition to shortening chat length, nurses with more previous experience also managed more simultaneous chats. This suggests that productivity gains from learning-by-doing may manifest across multiple dimensions simultaneously: nurses not only become faster at resolving individual chats, but also develop the capacity to handle a higher workload in parallel.

The magnitude is modest, but given the scale of digital services, such gains could be meaningful. The observed productivity gains may reflect improved clinical decision-making, more streamlined communication patterns, or more effective use of digital tools as familiarity increases ^5^. While the association is robust, causal interpretations should be made with caution, as unobserved patient or case-mix differences can influence chat length.

One potential concern is that “chat length” depends not only on the nurse’s speed but also on how fast patients respond. Average response times indicated that patients typically replied more quickly than nurses. We assume that patient response behaviour does not differ systematically across nurse experience groups. Under this assumption, patient response time shifts the overall level of chat length but does not bias the estimated experience slope. This gives us confidence that using chat length is a reasonable proxy for nurse productivity in the digital clinic setting. However, chat length does not capture other relevant factors, such as clinical quality or patient outcomes. It is also important to note that some of the very long answer times presented in the results may reflect inexperienced nurses’ hesitancy to close the chat in the event that the patient stops answering, rather than actual response delays of multiple hours.

We examined not only the length of chats, but also the simultaneous chats the nurses had. More experienced nurses had substantially more active chats than less experienced ones. However, since our assumption of the working day length is based on activity in the app and the data does not allow us to distinguish between patients’ and nurses’ activity robustly, it is possible that the observed working-day length reflects patients’ rather than nurses’ activity.

In summary, our findings suggest a learning curve in digital nursing: nurses become incrementally more efficient as they accumulate experience. We provide rare quantitative evidence in an area previously dominated by qualitative insights. While the time savings per chat are small, they are consistent and statistically robust. This insight could inform workforce planning and training for digital health services, highlighting the value of experience in improving productivity.

## Methods

### Data sources

We extracted detailed data on patients, nurses and chats from the public primary care digital clinic of Päijät-Häme WSC from April 2023 to August 2025. The data included events observed in the digital clinic chats for both patients and nurses, and the corresponding EHR entries, including diagnosis information. The Päijät-Häme WSC launched a new digital clinic platform in April 2023; before that, there was no patient-level data collected or reported from the digital clinic.

### Study design

We conducted a retrospective registry-based study. The study period began on April 20th 2023 and continued until the end of August 2025. All acute digital primary care chats with nurses in Päijät-Häme public digital clinic were included.

### Study population

The study population was extracted based on the digital clinic chats and nurses found within the study period (04/2023-08/2025). The digital clinic nurses were searched from the digital clinic data and EHR system, with the following inclusion and exclusion criteria:

#### Inclusion criteria

- Had a record of digital clinic chat(s) during the study period both in the digital clinic data and the corresponding EHR entries

#### Exclusion criteria

- No digital clinic or corresponding EHR entry found during the study period
- Other healthcare profession than nurse

### Definitions

#### Digital clinic chats

Digital clinic chats were patient-initiated chats in the digital clinic application, which may have included video calls. The chat was defined as a chat between the nurse and the patient, with the limitation that the chat had to start and end on the same day. This criterion was applied to distinguish genuine real-time chat consultations from non-urgent, illness follow-up–related chat exchanges, which in our dataset could extend over several months. To calculate the active chat time between the patient and the nurse, we assumed that the chat started when the patient entered the chat with the nurse for the first time, and ended at whichever occurred last: the final message or the end of a video call within the chat.

#### Symptom groups

Symptom groups, that is the symptoms prompting the digital clinic chat, were based on the diagnoses recorded in the EHR for the patient on the same day as the chat. Since there is no robust linking between the digital clinic application and the EHR record data, we had to assume that the primary care records written the same day for the same patient corresponded to the digital clinic chat. If there was more than one EHR record for the day, the one with a time stamp closest after the digital clinic chat was chosen as the source of symptom information.

Partly based on the code groups provided by Dahlberg et al. ^1^, the most common symptom codes were divided into symptom or disease area specific groups. These symptom groups were Respiratory, Dermatological, mental health, urinary tract infection (UTI), Ophthalmological, musculoskeletal, heartburn and upper stomach, gastroenteritis and sexually transmitted infections (STIs). Due to insufficient Ns and coverage in the smaller groups, only the five most common symptom groups were selected for further analyses: Respiratory, Dermatological, mental health, urinary tract infection (UTI) and Ophthalmological groups. The code definitions for each group are listed in Supplementary Information ST1 and the most common codes are listed in Supplementary Information ST2.

#### Nurses’ digital clinic work experience

The digital clinic work experience was defined as the number of previous digital clinic chats. Due to the experience of the digital clinic nurses being a continuous variable changing over time, the chat statistics were based on the experience group of the nurse at the time of that specific chat, including chat types later excluded from the outcome analysis, such as chats that started and ended on different days. This ensures that the experience measure reflects the nurse’s true workload history.

Digital work experience categories were defined as <10, 10–49, 50–99, 100–499, 500–999, 1,000–1,499 and ≥1,500 previous digital chats conducted by the individual nurse. These narrower categories at lower experience levels were chosen because the learning curve was expected to be steepest at the start of a nurse’s digital clinic career.

The data allowed us to observe the previous digital clinic work of the study population nurses throughout the study period. However, since the use of the digital clinic began in some of the Päijät-Häme WSC municipalities already before our study period, it is possible that some of our study population nurses have previous digital clinic work experience that we do not observe.

#### Nurses’ simultaneous chats

Chat-based work allows nurses to handle several patients at once, which can raise productivity, for example by reducing idle time while waiting for patients to reply. As information on nurses’ work shifts was not available, we derived activity measures from the start and end times of the chats, as defined above. For each chat, we identified the responsible nurse and the nurse’s experience group at the time of the chat.

Daily activity was measured at the level of the nurse-day. For each nurse and calendar day, we counted the number of chats handled and calculated the observed working-day length as the time from the start of the nurse’s first chat to the end of the last chat that day. The observed working day therefore excludes any time worked before the first or after the last chat, and on days with a single chat it equals the length of that chat.

Hourly activity was measured at the level of the nurse-hour. A chat was considered active during every clock hour between the hour in which it started and the hour in which it ended. For each nurse, day and hour, we counted the number of distinct chats active during that hour. Only hours in which the nurse had at least one active chat were included. This measure captures chats that overlapped within the same clock hour and does not necessarily mean the chats were open at the same moment.

If a nurse crossed an experience threshold during a day or hour, the nurse-day or nurse-hour was assigned to the experience group of the nurse’s most experienced chat in that period.

#### Response times

Due to data limitations, the response times could not be calculated for each individual digital clinic chat. However, an average response time for both patients and nurses was available from the data, which is presented in the results.

### Statistical analyses

We present proportions, means and medians (SD) where appropriate.

Model fit was compared across all specifications using the Akaike Information Criterion (AIC) and Bayesian Information Criterion (BIC).

To examine within-nurse changes in chat length as experience accumulated, a fixed effects (FE) model was estimated ^15^. The baseline linear FE model takes the form:

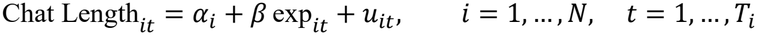

where

- chat length*_it_* denotes the length (in minutes) of chat *t* handled by nurse *i*,
- exp*_it_* denotes the nurse’s accumulated digital clinic experience at the time of chat *t*,
- *α_i_* is a nurse-specific intercept (fixed effect) capturing time-invariant differences in average chat length between nurses,
- *β* is the coefficient of interest measuring the within-nurse association between experience and chat length, and
- *u_it_* is an idiosyncratic error term with mean zero that may be serially correlated within nurses.

The fixed effects estimator can equivalently be written in the demeaned (within) form, where each nurse’s mean is subtracted from every variable and the regression is run on the deviations from individual means:

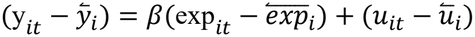

where 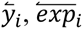 and 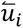 denote nurse-specific means.

Because each nurse contributed multiple observations, standard errors that ignore within-nurse correlation would be underestimated ^15^. We therefore obtained cluster-robust inference by adjusting the standard errors to be robust to heteroscedasticity and intra-cluster correlation, clustering the standard errors at the individual nurse level using the R package fixest.

To allow for non-linear learning effects, we estimated two additional FE specifications. First, an FE quadratic model ^19^:

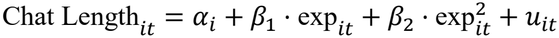

where *β*_1_captures the linear effect of experience on chat length and *β*_2_captures the curvature — that is, the extent to which the marginal effect of experience changes as experience accumulates. A statistically significant negative *β*_2_(given a negative *β*_1_) would indicate that the shortening of chats accelerates with experience, whereas a positive *β*_2_would indicate diminishing returns.

Second, an FE logarithmic model ^19^:

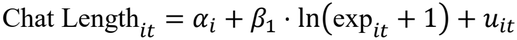

where the natural log transformation assumes that the marginal effect of experience is strongest in the early stages and gradually flattens as experience grows. A negative *β*_1_indicates that chats become shorter with experience at a decreasing rate. The constant +1 is added to avoid undefined values when experience equals zero. In both non-linear specifications, *α_i_*retains its interpretation as a nurse fixed effect and standard errors are clustered at the nurse level as described above.

For comparison, we also fitted corresponding pooled OLS models (linear, quadratic, and logarithmic) without fixed effects as baseline specifications. These models assume homogeneity across nurses and are therefore susceptible to omitted variable bias from unobserved nurse-level characteristics.

All analyses were conducted using R version 4.5.0. Statistical significance was evaluated at α = 0.05 (two-sided). P-values below 0.001 are reported as <0.001.

The study was approved by the Päijät-Häme Wellbeing Services County for secondary use of health data (decision number HA/5021/07.01.04.05/2025). The study was based on secondary use of pseudonymized administrative data. In accordance with the Finnish Act on the Secondary Use of Health and Social Data (552/2019) and the research permit, individual patient consent or separate ethical review were not required.

## Contributions

V.M. led the conceptualization and design of the study, conducted the data analysis, and drafted the initial manuscript. A.K. conducted the data analysis. M.K. and R-L.L. supervised the research process, provided methodological guidance, and critically revised the manuscript. A.D. supported the conceptualization and design of the study, and critically revised the manuscript. A.M. facilitated access to relevant data sources, and contributed to manuscript development. All authors read and approved the final manuscript.

## Acknowledgements

The authors acknowledge the support of Päijät-Häme Wellbeing Services County. The analysis was conducted as part of the lead author VM’s doctoral research at Turku School of Economics. The authors used Claude (Anthropic) and ChatGPT (OpenAI) to enhance the clarity and coherence of the manuscript; however, all content was critically reviewed, revised, and approved by the authors, who assume full responsibility for the accuracy and integrity of the final publication.

## Corresponding author

Vivi Mauno is the corresponding author of this research.

## Ethics declarations

AD is employed by Mehiläinen, the private healthcare provider that co-owns Harjun terveys and is responsible for developing and partly operating the digital clinic evaluated in this study. AD was previously employed by Harjun terveys. All other authors declare no financial or non-financial competing interests.

## Data availability

All data produced during this study are included in this published article or supplementary information. Due to data protection regulation, patient-level data cannot be shared.

## Code availability

The underlying code for this study is available at https://github.com/vmmauno/accumulated-experience-and-productivity-digital-clinics.

