## Supplementary Information for "Accumulated Nurse Experience and Productivity in a Public Digital Clinic"

## ST1

*Supplementary Table 1: Symptom grouping based on symptom codes given in the digital clinic visit*

| Symptom group | ICD-10 codes | ICPC-2 codes |
|---|---|---|
| Dermatological | L00-L99 | S01–S76; S81–S99 |
| Gastroenteritis | A08–A09 | D73 |
| Ophthalmological | H00, H01, H04.10, H10, H11.0, H11.3, B30.9, H20 | F01–F03, F13, F15, F16, F29, F70- F73, F75 |
| Respiratory | J00–J22 | R05, R08, R09, R21, R25, R71, R72, R74-78, R80, R83 |
| UTI | N30.0, N30.9 | U01, U02, U05, U07, U13, U70, U71, U72 |
| Mental health | F32, F33, F41, F43 | P01–P04, P25, P27, P29, P74, P76, P79, P99 |
| ***Other*** | | |
| No ICPC-2 or ICD-10 code | NA | NA |
| Musculoskeletal | M54.50, M54.51, M54.59, M25.51, M25.52, M25.56 | L02, L03, L08, L10, L15 |
| Heartburn and upper stomach | R12, R10.10, R10.1, R10.13 | D01-D03 |
| STIs | A56, A54, A60, A50–53, A59 | X70, X71, X73, X74, X90, X91, X92, X23, Y70, Y71, Y72, Y76, Y25 |

# ST2

*Supplementary Table 2: Most common symptom codes related to digital clinic chats*

| ***10 most common ICPC-2 codes related to the chat*** | |
| --- | --- |
| **ICPC-2 code** | **n (%)** |
| NA | 23,419 (19.7) |
| R74 | 12,356 (10.4) |
| P29 | 6,232 (5.2) |
| A98 | 4,516 (3.8) |
| -45[1] | 3,873 (3.3) |
| S29 | 3,096 (2.6) |
| R21 | 2,777 (2.3) |
| U02 | 2,721 (2.3) |
| -50[2] | 2,300 (1.9) |
| L17 | 2,002 (1.7) |
| ***5 most common ICD-10 diagnosis codes related to the chat, N (%)*** | |
| **ICD-10 code** | **n (%)** |
| NA | 104,265 (87.6) |
| N30.0 | 1,242 (1.0) |
| Z71.8 | 1,044 (0.9) |
| Z76.0 | 970 (0.8) |
| J06.9 | 470 (0.4) |
| H10.0 | 359 (0.3) |

*Notes:*

*1) WSC’s own coding: Follow up/health counsel*

*2) WSC’s own coding: Other preventing treatment*

# ST3

*Supplementary Table 3: Model fits, AIC and BIC, all and by symptom group*

| Symptom group | Model | AIC | BIC |
|---|---|---|---|
| **All** | FE (quadratic) | 1,231,169 | 1,233,649 |
| | FE (linear) | 1,231,393 | 1,233,863 |
| | FE (log) | 1,235,044 | 1,237,514 |
| | OLS (quadratic) | 1,240,180 | 1,240,219 |
| | OLS (linear) | 1,240,500 | 1,240,529 |
| | OLS (log) | 1,242,986 | 1,243,015 |
| **Dermatological** | FE (quadratic) | 135,433 | 136,001 |
| | FE (linear) | 135,441 | 136,002 |
| | FE (log) | 135,784 | 136,344 |
| | OLS (linear) | 137,223 | 137,245 |
| | OLS (quadratic) | 137,225 | 137,255 |
| | OLS (log) | 137,353 | 137,375 |
| **Mental health** | FE (quadratic) | 86,626 | 87,431 |
| | FE (linear) | 86,628 | 87,425 |
| | FE (log) | 86,796 | 87,594 |
| | OLS (quadratic) | 87,865 | 87,893 |
| | OLS (linear) | 87,925 | 87,947 |
| | OLS (log) | 87,960 | 87,981 |
| **Ophthalmological** | FE (quadratic) | 56,479 | 56,815 |
| | FE (linear) | 56,490 | 56,820 |
| | FE (log) | 56,624 | 56,954 |
| | OLS (quadratic) | 57,203 | 57,229 |
| | OLS (linear) | 57,210 | 57,230 |
| | OLS (log) | 57,294 | 57,313 |
| **Other** | FE (quadratic) | 699,009 | 701,205 |
| | FE (linear) | 699,163 | 701,351 |
| | FE (log) | 701,248 | 703,436 |

| | | | |
| --- | --- | --- | --- |
| | OLS (quadratic) | 704,369 | 704,405 |
| | OLS (linear) | 704,532 | 704,560 |
| | OLS (log) | 705,959 | 705,986 |
| **Respiratory** | FE (quadratic) | 191,109 | 191,580 |
| | FE (linear) | 191,202 | 191,665 |
| | FE (log) | 192,129 | 192,592 |
| | OLS (quadratic) | 192,825 | 192,856 |
| | OLS (linear) | 192,899 | 192,923 |
| | OLS (log) | 193,462 | 193,485 |
| **Urinary tract infection** | FE (quadratic) | 58,277 | 58,596 |
| | FE (linear) | 58,296 | 58,608 |
| | FE (log) | 58,475 | 58,787 |
| | OLS (quadratic) | 58,861 | 58,887 |
| | OLS (linear) | 58,872 | 58,892 |
| | OLS (log) | 58,967 | 58,987 |

# ST4

*Supplementary Table 4: Nurse fixed effects and OLS estimates, all and by symptom group*

| Symptom group | Model | Term | Estimate | Std. error | 95% CI low | 95% CI high | Statistic | p-value |
|---|---|---|---|---|---|---|---|---|
| All | FE (linear) | exp | -5.95e-03 | 5.86e-04 | -7.11e-03 | -4.80e-03 | -10.16 | <0.001 |
| | FE (log) | log(exp + 1) | -7.95e+00 | 1.21e+00 | -1.03e+01 | -5.57e+00 | -6.59 | <0.001 |
| | FE (quadratic) | I(I(exp^2)) | -3.83e-07 | 2.60e-07 | -8.96e-07 | 1.30e-07 | -1.47 | 0.142 |
| | FE (quadratic) | exp | -3.00e-03 | 2.60e-03 | -8.11e-03 | 2.11e-03 | -1.16 | 0.249 |
| | OLS (log) | (Intercept) | 7.20e+01 | 6.90e-01 | 7.06e+01 | 7.34e+01 | 104.30 | <0.001 |
| | OLS (log) | log(exp + 1) | -4.29e+00 | 9.23e-02 | -4.47e+00 | -4.11e+00 | -46.51 | <0.001 |
| | OLS (quadratic) | (Intercept) | 4.82e+01 | 2.65e-01 | 4.77e+01 | 4.87e+01 | 181.85 | <0.001 |
| | OLS (quadratic) | I(exp^2) | -4.13e-07 | 2.30e-08 | -4.58e-07 | -3.68e-07 | -17.94 | <0.001 |
| | OLS (quadratic) | exp | -8.71e-04 | 1.77e-04 | -1.22e-03 | -5.23e-04 | -4.91 | <0.001 |
| Dermatological | FE (linear) | exp | -5.66e-03 | 6.12e-04 | -6.88e-03 | -4.44e-03 | -9.24 | <0.001 |
| | FE (log) | log(exp + 1) | -8.52e+00 | 1.37e+00 | -1.12e+01 | -5.80e+00 | -6.24 | <0.001 |
| | FE (quadratic) | I(I(exp^2)) | -2.27e-07 | 2.67e-07 | -7.60e-07 | 3.05e-07 | -0.85 | 0.397 |
| | FE (quadratic) | exp | -3.88e-03 | 2.64e-03 | -9.13e-03 | 1.37e-03 | -1.47 | 0.145 |
| | OLS (log) | (Intercept) | 1.04e+02 | 2.49e+00 | 9.94e+01 | 1.09e+02 | 41.90 | <0.001 |
| | OLS (log) | log(exp + 1) | -7.66e+00 | 3.26e-01 | -8.30e+00 | -7.02e+00 | -23.53 | <0.001 |

| | | | | | | | | |
|---|---|---|---|---|---|---|---|---|
| | OLS (quadratic) | (Intercept) | 6.01e+01 | 9.00e-01 | 5.83e+01 | 6.18e+01 | 66.76 | <0.001 |
| | OLS (quadratic) | I(exp^2) | -3.16e-08 | 6.92e-08 | -1.67e-07 | 1.04e-07 | -0.46 | 0.649 |
| | OLS (quadratic) | exp | -4.29e-03 | 5.62e-04 | -5.39e-03 | -3.18e-03 | -7.63 | <0.001 |
| Mental health | FE (linear) | exp | -8.36e-03 | 1.03e-03 | -1.04e-02 | -6.33e-03 | -8.15 | <0.001 |
| | FE (log) | log(exp + 1) | -6.07e+00 | 1.09e+00 | -8.23e+00 | -3.91e+00 | -5.56 | <0.001 |
| | FE (quadratic) | I(I(exp^2)) | 2.70e-07 | 3.42e-07 | -4.08e-07 | 9.48e-07 | 0.79 | 0.431 |
| | FE (quadratic) | exp | -1.03e-02 | 3.18e-03 | -1.66e-02 | -4.01e-03 | -3.24 | 0.002 |
| | OLS (log) | (Intercept) | 4.23e+01 | 1.62e+00 | 3.92e+01 | 4.55e+01 | 26.14 | <0.001 |
| | OLS (log) | log(exp + 1) | -1.72e-01 | 2.65e-01 | -6.91e-01 | 3.47e-01 | -0.65 | 0.517 |
| | OLS (quadratic) | (Intercept) | 4.04e+01 | 6.07e-01 | 3.92e+01 | 4.16e+01 | 66.60 | <0.001 |
| | OLS (quadratic) | I(exp^2) | -9.29e-07 | 1.18e-07 | -1.16e-06 | -6.98e-07 | -7.90 | <0.001 |
| | OLS (quadratic) | exp | 4.07e-03 | 7.75e-04 | 2.55e-03 | 5.59e-03 | 5.26 | <0.001 |
| Ophthalmological | FE (linear) | exp | -4.84e-03 | 6.85e-04 | -6.21e-03 | -3.46e-03 | -7.07 | <0.001 |
| | FE (log) | log(exp + 1) | -6.82e+00 | 1.31e+00 | -9.46e+00 | -4.19e+00 | -5.21 | <0.001 |
| | FE (quadratic) | I(I(exp^2)) | -4.07e-07 | 2.25e-07 | -8.58e-07 | 4.45e-08 | -1.81 | 0.076 |
| | FE (quadratic) | exp | -1.64e-03 | 2.26e-03 | -6.19e-03 | 2.91e-03 | -0.72 | 0.473 |
| | OLS (log) | (Intercept) | 8.41e+01 | 3.96e+00 | 7.63e+01 | 9.18e+01 | 21.24 | <0.001 |
| | OLS (log) | log(exp + 1) | -5.32e+00 | 5.15e-01 | -6.33e+00 | -4.31e+00 | -10.34 | <0.001 |

| | | | | | | | | |
|---|---|---|---|---|---|---|---|---|
| | OLS (quadratic) | (Intercept) | 5.21e+01 | 1.41e+00 | 4.94e+01 | 5.49e+01 | 37.04 | <0.001 |
| | OLS (quadratic) | I(exp^2) | -3.27e-07 | 1.07e-07 | -5.38e-07 | -1.17e-07 | -3.05 | 0.002 |
| | OLS (quadratic) | exp | -1.11e-03 | 8.71e-04 | -2.82e-03 | 5.96e-04 | -1.28 | 0.202 |
| Other | FE (linear) | exp | -6.07e-03 | 6.25e-04 | -7.30e-03 | -4.84e-03 | -9.71 | <0.001 |
| | FE (log) | log(exp + 1) | -8.01e+00 | 1.30e+00 | -1.06e+01 | -5.46e+00 | -6.19 | <0.001 |
| | FE (quadratic) | I(I(exp^2)) | -4.34e-07 | 2.72e-07 | -9.69e-07 | 1.01e-07 | -1.60 | 0.112 |
| | FE (quadratic) | exp | -2.74e-03 | 2.72e-03 | -8.11e-03 | 2.62e-03 | -1.01 | 0.315 |
| | OLS (log) | (Intercept) | 7.42e+01 | 9.46e-01 | 7.24e+01 | 7.61e+01 | 78.48 | <0.001 |
| | OLS (log) | log(exp + 1) | -4.52e+00 | 1.26e-01 | -4.76e+00 | -4.27e+00 | -35.81 | <0.001 |
| | OLS (quadratic) | (Intercept) | 4.95e+01 | 3.68e-01 | 4.88e+01 | 5.02e+01 | 134.36 | <0.001 |
| | OLS (quadratic) | I(exp^2) | -4.06e-07 | 3.15e-08 | -4.68e-07 | -3.44e-07 | -12.87 | <0.001 |
| | OLS (quadratic) | exp | -1.13e-03 | 2.43e-04 | -1.61e-03 | -6.57e-04 | -4.66 | <0.001 |
| Respiratory | FE (linear) | exp | -6.20e-03 | 5.70e-04 | -7.34e-03 | -5.06e-03 | -10.88 | <0.001 |
| | FE (log) | log(exp + 1) | -8.48e+00 | 1.42e+00 | -1.13e+01 | -5.63e+00 | -5.96 | <0.001 |
| | FE (quadratic) | I(I(exp^2)) | -5.48e-07 | 2.91e-07 | -1.13e-06 | 3.35e-08 | -1.89 | 0.064 |
| | FE (quadratic) | exp | -1.99e-03 | 2.81e-03 | -7.61e-03 | 3.64e-03 | -0.71 | 0.482 |
| | OLS (log) | (Intercept) | 7.86e+01 | 2.00e+00 | 7.47e+01 | 8.25e+01 | 39.30 | <0.001 |
| | OLS (log) | log(exp + 1) | -5.74e+00 | 2.60e-01 | -6.25e+00 | -5.23e+00 | -22.09 | <0.001 |

| | | | | | | | | |
|---|---|---|---|---|---|---|---|---|
| | OLS (quadratic) | (Intercept) | 4.35e+01 | 6.95e-01 | 4.22e+01 | 4.49e+01 | 62.59 | <0.001 |
| | OLS (quadratic) | I(exp^2) | -4.74e-07 | 5.42e-08 | -5.80e-07 | -3.68e-07 | -8.74 | <0.001 |
| | OLS (quadratic) | exp | -6.77e-04 | 4.33e-04 | -1.53e-03 | 1.71e-04 | -1.56 | 0.118 |
| Urinary tract infection | FE (linear) | exp | -5.34e-03 | 4.63e-04 | -6.27e-03 | -4.41e-03 | -11.54 | <0.001 |
| | FE (log) | log(exp + 1) | -8.04e+00 | 1.09e+00 | -1.02e+01 | -5.86e+00 | -7.41 | <0.001 |
| | FE (quadratic) | I(I(exp^2)) | -4.85e-07 | 2.19e-07 | -9.26e-07 | -4.50e-08 | -2.22 | 0.032 |
| | FE (quadratic) | exp | -1.48e-03 | 2.11e-03 | -5.73e-03 | 2.76e-03 | -0.70 | 0.486 |
| | OLS (log) | (Intercept) | 8.16e+01 | 4.07e+00 | 7.36e+01 | 8.96e+01 | 20.06 | <0.001 |
| | OLS (log) | log(exp + 1) | -6.09e+00 | 5.24e-01 | -7.12e+00 | -5.07e+00 | -11.63 | <0.001 |
| | OLS (quadratic) | (Intercept) | 4.34e+01 | 1.38e+00 | 4.06e+01 | 4.61e+01 | 31.34 | <0.001 |
| | OLS (quadratic) | I(exp^2) | -3.66e-07 | 1.00e-07 | -5.62e-07 | -1.69e-07 | -3.65 | <0.001 |
| | OLS (quadratic) | exp | -8.71e-04 | 8.29e-04 | -2.50e-03 | 7.55e-04 | -1.05 | 0.294 |

## ST5

*Supplementary Table 5: Final analytical samples for FE analysis; all and by symptom group*

| Symptom group | N of chats | N of singletons | N final sample, chats | N of nurses | N final sample, nurses |
| --- | --- | --- | --- | --- | --- |
| All | 118,951 | 23 | 118,928 | 277 | 254 |
| Other | 67,157 | 30 | 67,127 | 269 | 239 |
| Respiratory | 18,968 | 19 | 18,949 | 77 | 58 |
| Dermatological | 13,060 | 43 | 13,017 | 117 | 74 |
| Mental health | 8,614 | 25 | 8,589 | 137 | 112 |
| Urinary tract infection | 5,683 | 21 | 5,662 | 67 | 46 |
| Ophthalmological | 5,469 | 28 | 5,441 | 77 | 49 |

# ST6

*Supplementary Table 6: Joint Wald test results for FE quadratic specification, clustered at the nurse level*

| **Symptom group** | **F-stat** | **df1** | **df2** | **p-value** |
|---|---|---|---|---|
| All | 131.26 | 2 | 253 | <0.001 |
| Dermatological | 86.94 | 2 | 73 | <0.001 |
| Mental health | 67.93 | 2 | 111 | <0.001 |
| Respiratory | 131.94 | 2 | 57 | <0.001 |
| Urinary tract infection | 70.76 | 2 | 45 | <0.001 |
| Ophthalmological | 34.45 | 2 | 48 | <0.001 |
| Other | 130.21 | 2 | 238 | <0.001 |

# ST7

*Supplementary Table 7: Number of chats per day and observed working-day length per nurse experience group*

| Nurses’ experience group | Chats per day, mean | Chats per day, median | Chats per day, min | Chats per day, max | Chats per day, SD | Day length (h), mean | Day length (h), median | Day length (h), min | Day length (h), max | Day length (h), SD |
|---|---|---|---|---|---|---|---|---|---|---|
| All | 9.94 | 9.00 | 1.00 | 60.00 | 7.72 | 5.27 | 6.32 | <0.01 | 19.17 | 3.06 |
| <10 | 1.38 | 1.00 | 1.00 | 7.00 | 0.93 | 1.12 | 0.46 | <0.01 | 11.18 | 1.71 |
| 10–49 | 2.38 | 1.00 | 1.00 | 21.00 | 2.88 | 2.03 | 0.76 | <0.01 | 10.11 | 2.46 |
| 50–99 | 3.58 | 2.00 | 1.00 | 51.00 | 4.64 | 2.73 | 1.39 | <0.01 | 15.50 | 3.02 |
| 100–499 | 5.93 | 4.00 | 1.00 | 43.00 | 5.98 | 4.17 | 4.43 | <0.01 | 15.46 | 3.04 |
| 500–999 | 10.02 | 9.00 | 1.00 | 38.00 | 7.31 | 5.61 | 6.52 | <0.01 | 14.11 | 2.78 |
| 1,000–1,499 | 12.92 | 13.00 | 1.00 | 43.00 | 7.19 | 6.45 | 7.13 | <0.01 | 14.36 | 2.31 |
| ≥1,500 | 14.19 | 14.00 | 1.00 | 60.00 | 6.62 | 6.78 | 7.18 | <0.01 | 19.17 | 2.08 |

# ST8

*Supplementary Table 8: Average response times, all nurses and patients*

| Response time (min) | n patients | % patients | n nurses | % nurses |
|---|---|---|---|---|
| < 5 | 26,685 | 79.5 | 147 | 53.1 |
| 5–10 | 4,074 | 12.1 | 45 | 16.2 |
| 10–15 | 1,164 | 3.5 | 25 | 9.0 |
| 15–30 | 1,125 | 3.4 | 28 | 10.1 |
| 30–60 | 394 | 1.2 | 17 | 6.1 |
| 60–120 | 94 | 0.3 | *NR*[2] | *NR*[2] |
| 120–240 | 34 | 0.1 | 7 | 2.5 |
| 240+ | 5 | <0.1 | *NR*[2] | *NR*[2] |
| Total | 33,575 | 100.0 | 277 | 100.0 |

*Notes: Response times were derived from the mean nurse and patient chat response times recorded in the data. As such, they represent aggregated averages rather than the response time for any individual digital clinic chat.*

1) *For 2,157 patients, the mean response time was not found.*
2) *NR = not reported. In accordance with data protection requirements, cells with fewer than three observations ($n < 3$) are not reported. Additional cells have been suppressed where the suppressed value could otherwise be derived from other reported figures or totals.*

# SF1

*Supplementary Figure 1. Predicted chat length (minutes) from the nurse fixed effects quadratic model (purple line) overlaid with binned raw means (grey points, bins of 100 chats). Point size is proportional to the number of observations per bin. Shaded areas represent 95% confidence intervals based on cluster-robust standard errors at the nurse level. Axes are unrestricted to show the full data range. Total sample: n = 118,928 chats handled by 254 nurses.*

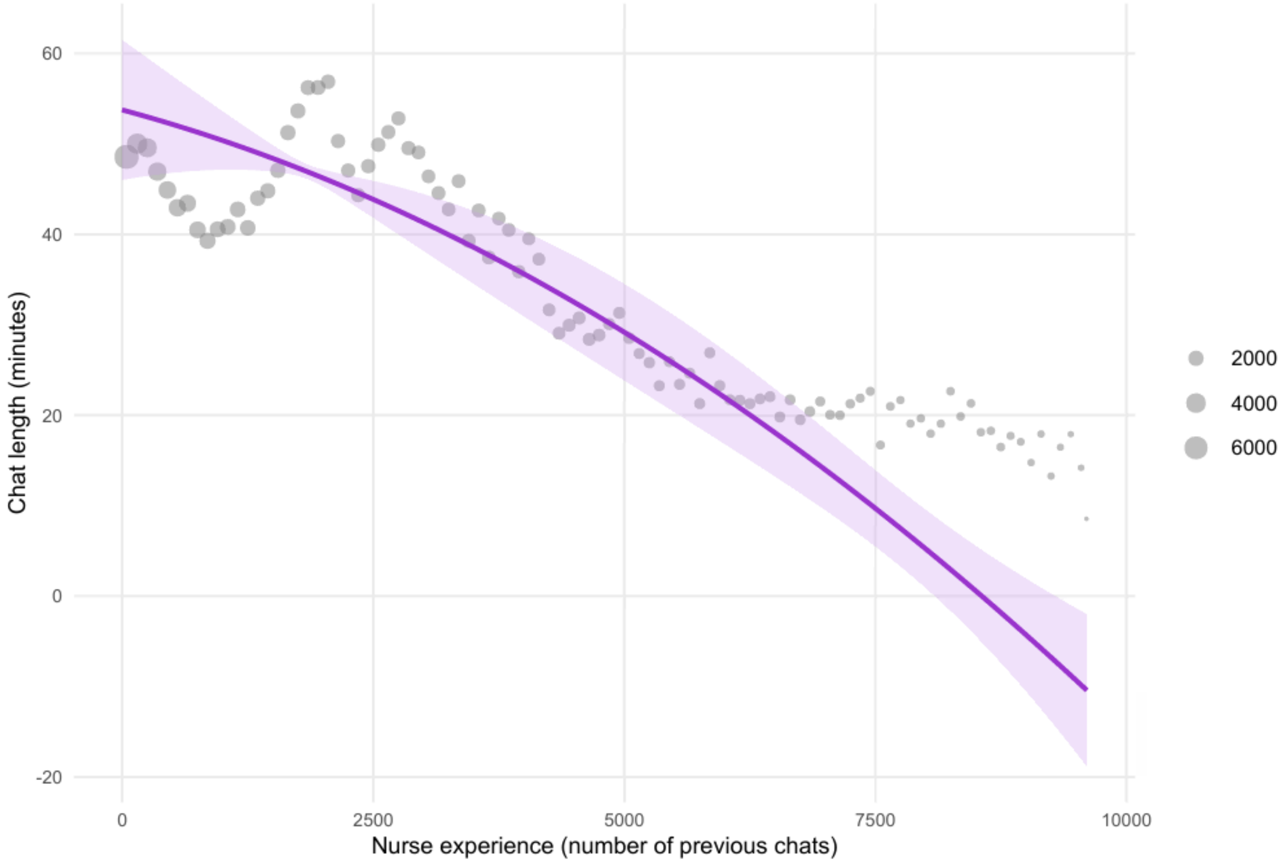

# SF2

*Supplementary Figure 2. Predicted chat length (minutes) from the nurse fixed effects quadratic model (purple line) overlaid with binned raw means (grey points, bins of 100 chats), stratified by symptom group. Point size is proportional to the number of observations per bin. Shaded areas represent 95% confidence intervals based on cluster-robust standard errors at the nurse level. Axes are unrestricted to show the full data range. Total sample: n = 118,928 chats handled by 254 nurses.*

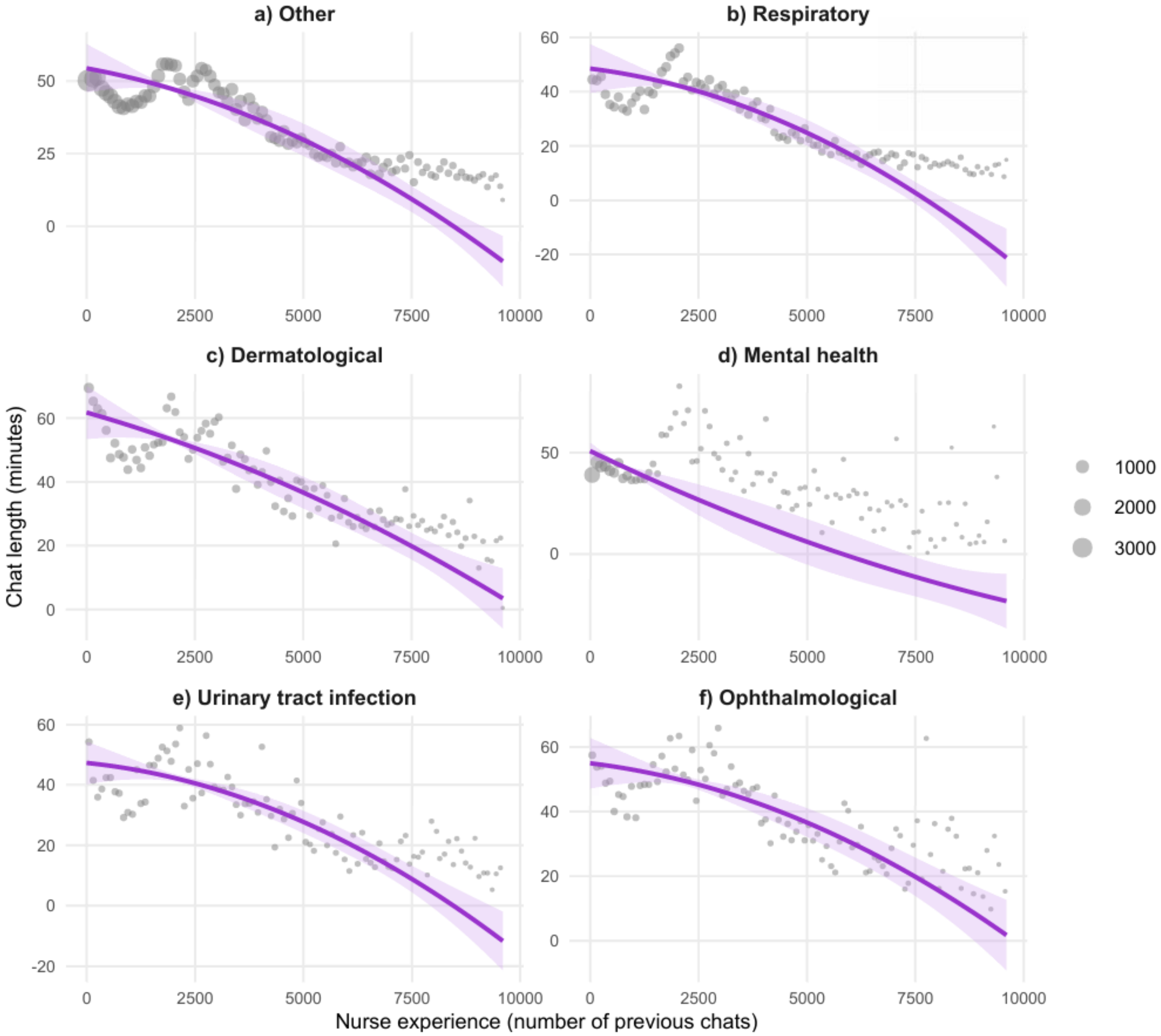

# SF3

*Supplementary Figure 3. Predicted chat length (minutes) from the OLS models. Shaded areas represent 95% confidence intervals based on standard errors. Total sample: n = 118,951 chats handled by 277 nurses.*

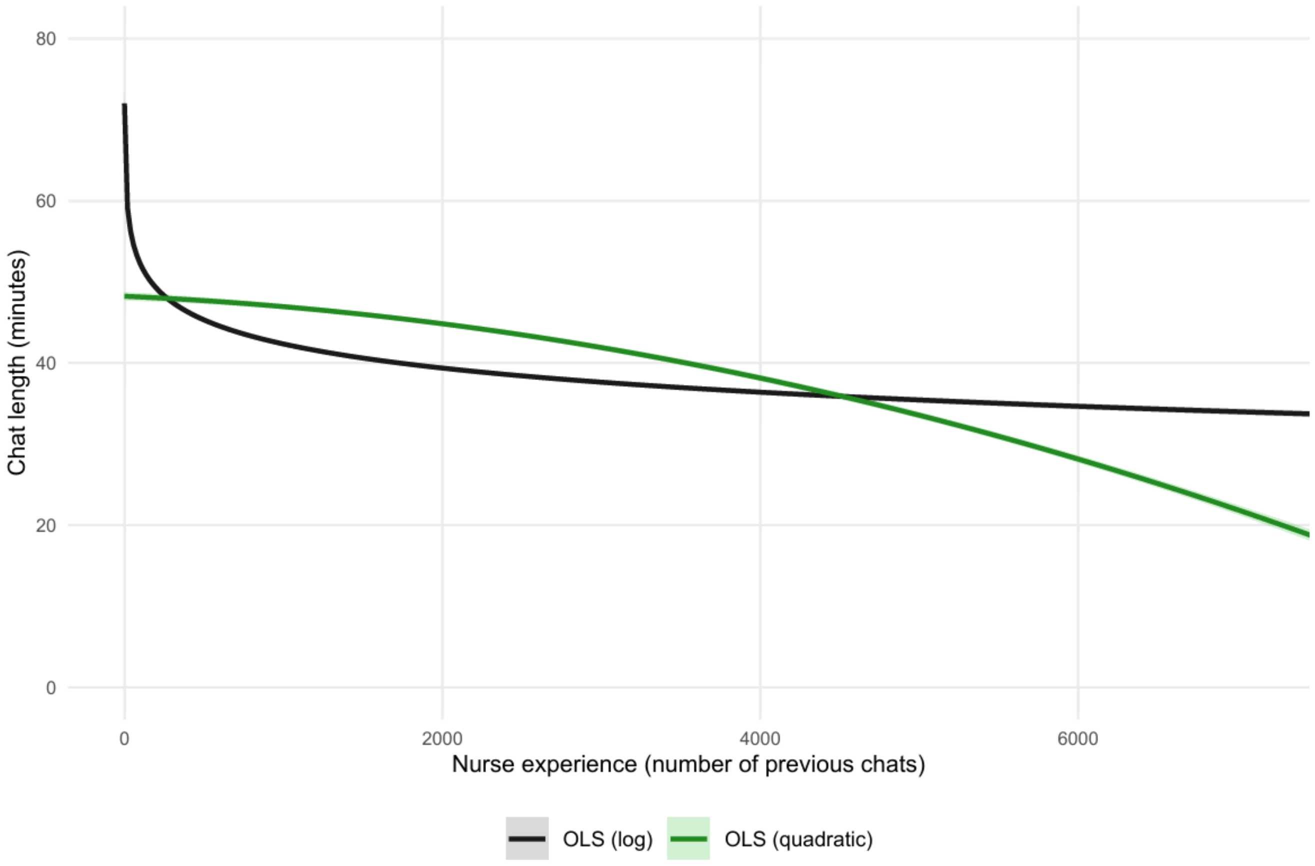

# SF4

*Supplementary Figure 4. Predicted chat length (minutes) from the OLS models, stratified by symptom group. Shaded areas represent 95% confidence intervals based on standard errors. Total sample: n = 118,951 chats handled by 277 nurses.*

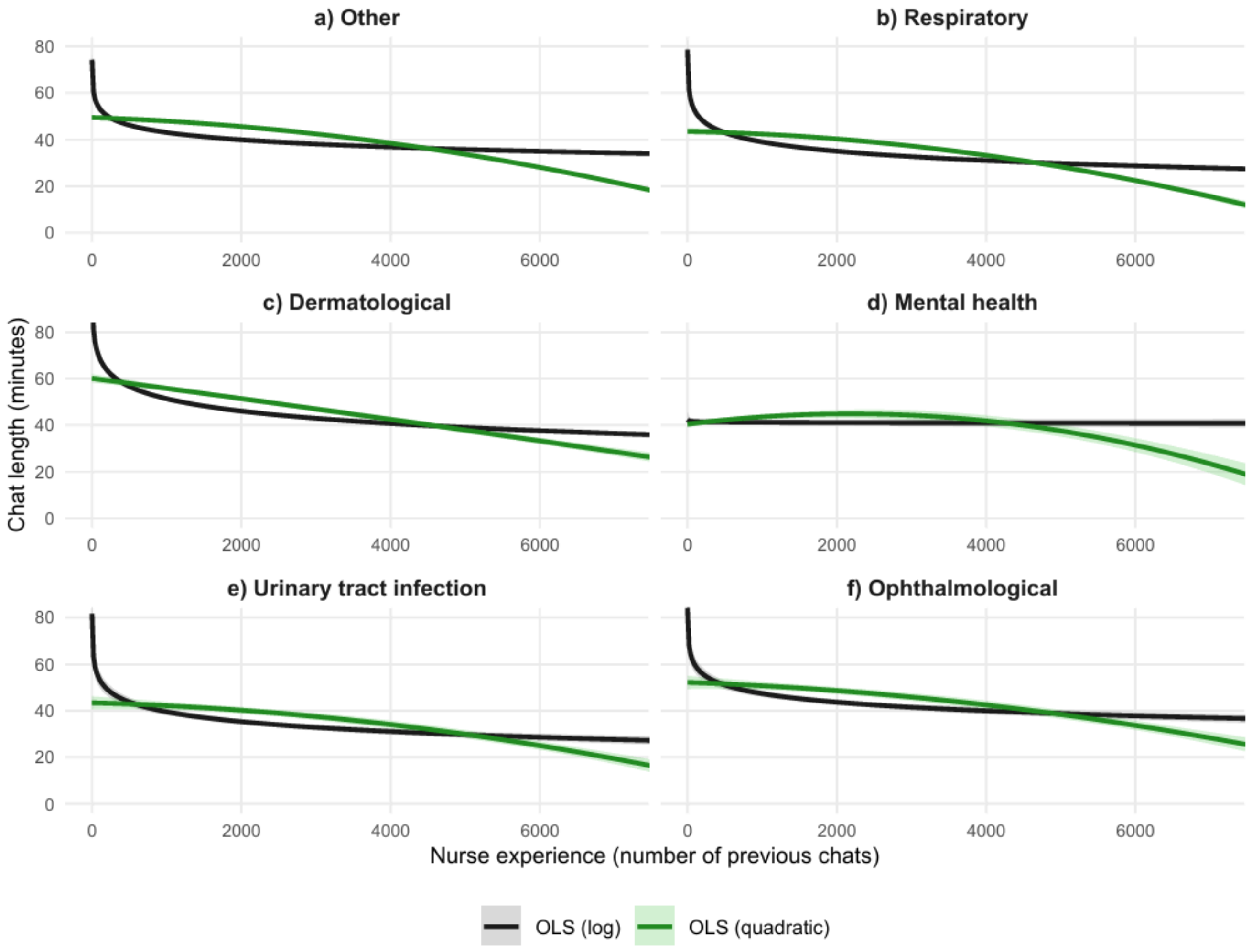
